# Concurrent agreement between a smartphone-based and a wearable sensor system for postural sway analysis in the assessment of individuals with acute vertigo

**DOI:** 10.64898/2026.12.15.26370394

**Authors:** Erik Faergemann, Helena Grip, Solmaz Surano, Jonatan Salzer, Fredrik Öhberg

## Abstract

**Background:** Quantitative assessment of postural sway may facilitate balance evaluation in persons with acute vestibular syndrome (AVS), but established motion-analysis systems can be difficult to implement in clinical practice. This study assessed agreement between a smartphone-based system and a wearable sensor system across a broad range of balance performance, for potential use in the evaluation of the effects of rehabilitation in AVS.

**Methods:** Fifty-four healthy participants and 28 participants with AVS performed standing balance tasks on a foam pad, combining open/closed eyes and head still/turning. Pelvic movement was recorded simultaneously by both systems. Sway magnitude, sway-path velocity, and sway-path acceleration were calculated. Agreement was assessed using intraclass correlation coefficients (ICC) and Bland-Altman analyses. Task differences were assessed using Friedman’s test with Dunn’s comparisons.

**Results:** In the combined cohort, agreement was good to excellent across tasks for sway magnitude (ICC 0.88-0.94), sway-path velocity (ICC 0.92-0.98), and sway-path acceleration (ICC 0.95-0.96). Regression-based Bland-Altman analyses demonstrated proportional bias for all outcomes. Both systems differentiated between balance tasks of varying difficulty in healthy participants. During the eyes-open task, all three smartphone-derived outcomes were higher in participants with AVS than in healthy participants (all p < 0.001; effect sizes r = 0.48–0.58).

**Conclusion:** The smartphone-based system demonstrated good to excellent agreement with the wearable sensor system in the combined cohort and detected greater postural sway in participants with AVS. These findings support its potential as an accessible option for quantitative balance assessment in individuals with AVS.

## Introduction

Balance impairment affects the ability to live independently, as mobility without the risk of falls or injury is necessary to perform activities of daily living [1–3]. It can have multiple causes, such as vestibular disorders, neurological disorders and aging [4]. Quantitative measurements that can be easily carried out in a clinical setting may help to evaluate treatment effects and monitor development over time.

Clinical balance assessment commonly relies on tests such as Romberg’s test and tandem gait assessment. Although inexpensive and easy to administer, these methods have limited precision for quantifying balance impairment [5]. To evaluate new treatment methods for balance impairment, improved techniques are needed to analyze and quantify balance function. Refined analyses of the effects of different interventions may be possible with more precise and standardized applications.

The gold standard for functional evaluation of balance often involves the use of optical 3-dimensional camera systems equipped with reflective markers attached to the skin [6]. Currently, detailed movement analysis based on such technique requires referral to a movement laboratory where the equipment is available. Wearable sensor systems offer a more accessible alternative [7], but implementation may be limited by the need for multiple sensors and extensive data processing. In many situations, balance can be adequately assessed from a single body segment, such as the pelvis. Smartphones equipped with embedded inertial sensors provide a simple and widely available means of collecting such data [8,9]. The smartphone-based system used in the present study utilizes embedded inertial sensors and has previously been validated for analysis of arm function [10,11]. Previous studies using smartphone applications to measure balance have generally focused on feasibility or methodological development rather than concurrent agreement with validated wearable sensor systems [12–15]. Furthermore, conditions potentially affecting balance are not always disclosed, which complicates interpretation and comparison of findings [16].

Acute Vestibular Syndrome (AVS) is commonly associated with postural instability and increased postural sway during the acute phase due to unilateral vestibular dysfunction [17]. As balance function gradually improves through vestibular compensation [18], objective balance measurements may be valuable for monitoring recovery and assessing treatment outcomes. Smartphone-based assessment systems could provide a practical and accessible method for repeated balance evaluations in routine clinical care. However, before such systems can be more widely implemented, their agreement with established measurement methods must be demonstrated in clinically relevant patient populations, including individuals with AVS.

This study aimed to assess the concurrent agreement between a smartphone-based system and a wearable pelvic sensor for measuring balance during four balance tasks of varying difficulty in healthy participants and individuals with AVS. A secondary aim was to determine whether the smartphone-based system was sensitive enough to differ between AVS and healthy controls.

## Methods

### Study design

The present study was a methodological agreement study comparing a smartphone-based balance assessment system with a wearable sensor system. Participants were recruited as part of a larger research project on vestibular rehabilitation after acute vestibular syndrome (AVS), and healthy controls recruited separately. The analysis focused specifically on postural sway measurements obtained during standing balance tasks.

Healthy participants were recruited through convenience sampling at the University Hospital of Umeå between December 2022 and February 2023, whereas participants with AVS were recruited from a multicenter randomized controlled trial conducted between October 2021 and December 2024 [19].

All participants were aged 18 years or older and provided written informed consent. Baseline data included age, height, weight and the Swedish version of the Vertigo Symptom Scale Short Form questionnaire (VSS-SF) [20]. Healthy participants were screened for current and previous medication use, substance use, and medical conditions that could affect balance measurements. Those scoring >2 on the VSS-SF vertigo subscale or having conditions known to influence balance were excluded [17,21–30].

Participants with AVS presented with acute-onset dizziness or vertigo (<24 h) accompanied by spontaneous or gaze-evoked nystagmus. Exclusion criteria included pre-existing vestibular or neurological disorders, medications affecting balance, and other factors expected to interfere with participation or balance assessment. Valid simultaneous measurements from both systems were required for inclusion in the present study.

The participants included in the present study were also part of a previously published study evaluating gait using the wearable sensor system [31]. Whereas the previous study focused on gait outcomes, the present study evaluates postural sway during balance tasks of varying difficulty, and agreement between measurement systems. The study was conducted in accordance with the Declaration of Helsinki and approved by the Swedish Ethical Review Authority (Ref. No. CIV-21-05-036744; Ref. No. 2022-03735-01). All participants provided written informed consent before inclusion.

### Experimental setup

Each participant’s balance performance was measured simultaneously using both a smartphone-based system (ErgoExposure running on an iPhone SE 2020; AnyMo AB, Umeå, Sweden) and a wearable sensor system (MoLab™, AnyMo AB, Umeå, Sweden). The wearable sensor system collected synchronized data from seven inertial motion sensors [32,33] from which pelvic sensor data were analyzed. The smartphone, using its integrated inertial sensor, was secured to the lower back directly above the pelvic sensor (Figure 1).

A viscoelastic balance pad (CF45, Bima Plastteknik AB, Sweden) was used to provoke instability during standing.

**Figure 1.**
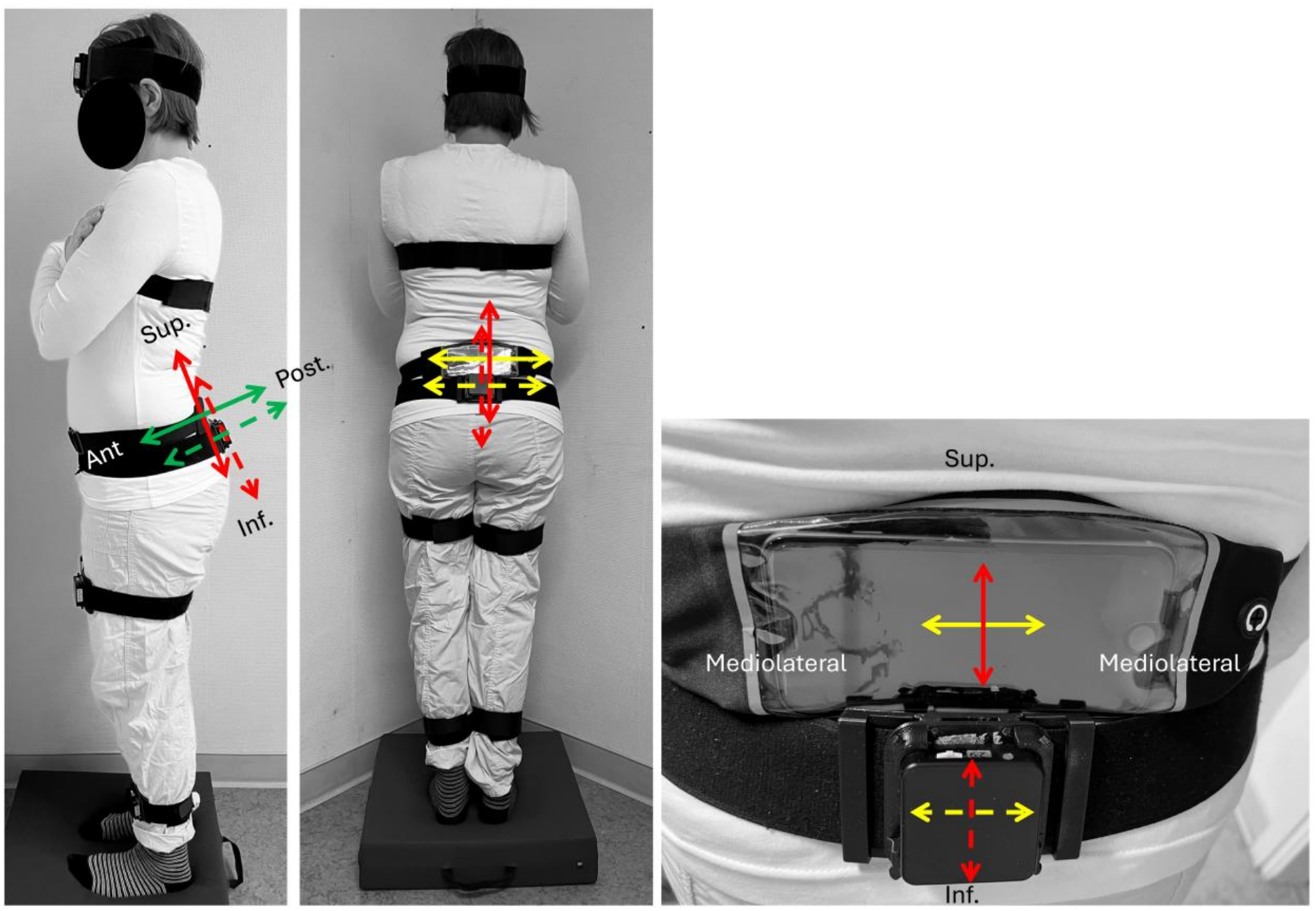
Attachment of the wearable sensor system, running belt, and position on the balance pad. Anteroposterior, superoinferior and mediolateral directions are displayed in green, red, and yellow, respectively. The directions for the smartphone-based system are illustrated with solid lines, while the wearable sensor system’s pelvic sensor directions are illustrated with dashed lines.

### Tasks

Participants completed four standing balance tasks on a balance pad, stepping briefly off the balance pad between each task. The four tasks involved standing on the balance pad combined with the following conditions: 1) eyes open; 2) eyes closed; 3) eyes open while turning their head from side to side; and 4) eyes closed while turning their head from side to side.

Each task began with the participant standing on the floor, providing a baseline recording for drift correction, before stepping onto the balance pad. Participants stood with their feet together, arms crossed over the chest, and gaze directed forward (Figure 1).

Participants attempted to maintain balance for up to 30 seconds, with duration recorded using a stopwatch. The task was terminated if balance was lost, requiring a step or arm movement. During head-turning tasks, a metronome set to 20 BPM was used to facilitate rhythmic head movement, corresponding to 20 complete head-turn cycles per minute (from one side to the other and back again) [34]. For safety reasons, the balance pad was positioned in a corner with the examiner standing nearby to mitigate risks of falling.

### Data pre-processing and calculation of postural sway measures

Data from the wearable sensor system were pre-processed using the MoLab™ Analysis software. Baseline recordings collected prior to each task were used for drift correction and alignment of the sensor coordinate systems. Pelvic kinematics were then calculated in a segment model coordinate system, where the Z-, Y-, and X-axes represented the superoinferior, anteroposterior, and mediolateral directions, respectively (Figure 1). Pelvic angle and angular velocity were estimated using a sensor-fusion algorithm [35]. Task initiation was identified from the animated segment model and angular data. Task termination (stop) was defined by the stopwatch-recorded duration (maximum 30 s or until balance was lost). The initiation and stop events defined the data segment used for further analysis (Figure 2). Sensor data (Pelvic gyroscopic data and accelerometer data) and event markers were then exported to MATLAB (MathWorks, Natick, MA, USA) for further analysis.

**Figure 2.**
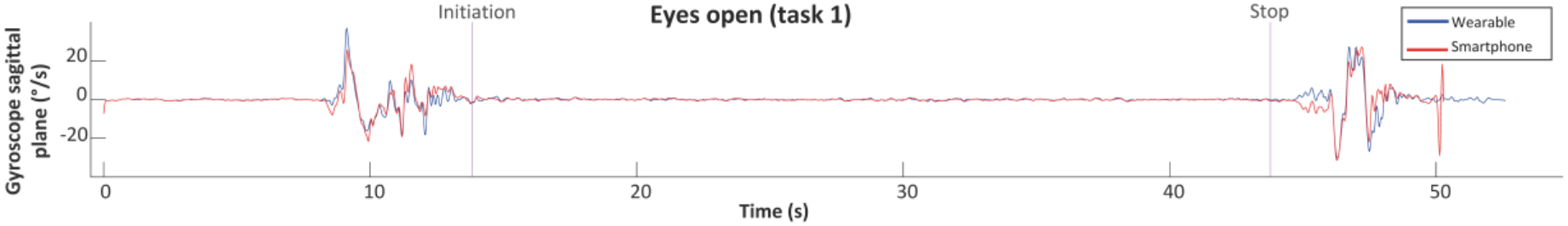
Synchronized data in MATLAB between the smartphone-based system and the wearable sensor system. The initiation and stop are visualized by vertical lines at the start and end of each task.

Smartphone gyroscopic and accelerometer data were sampled at 40 Hz and time-stamped using the internal smartphone clock. Wearable sensor data were sampled at 100 Hz and resampled to 40 Hz using linear interpolation to match the smartphones sampling rate. The influence of resampling was evaluated by comparing outcomes calculated from the original 100 Hz wearable sensor system data with those calculated from the 40 Hz resampled data in the healthy cohort.

Signals were bidirectionally low-pass filtered (second-order Butterworth, 5 Hz) [36]. To align the datasets, the Z-axis Euler angle from the smartphone-based system was cross-correlated with the Z-axis pelvic joint angle from the wearable sensor system. The lag yielding the maximum cross-correlation was used for temporal alignment.

Sway magnitude (°) was defined as the standard deviation (SD) of the angular position in all three planes (axial, sagittal and coronal). To reduce errors arising from sensor axis misalignment, the mean sway magnitude across all three planes was analyzed.

The sway-path was analyzed to capture irregularities (jerkiness) in pelvic movement [37]. Cumulative gyroscope- and accelerometer-based trajectories were calculated over the analyzed interval and expressed as time-normalized sway data by dividing the trajectories by trial duration (T), where T represents total movement time. The resulting time-normalized measures were termed sway-path velocity and sway-path acceleration, derived from gyroscopic data (°/s) and accelerometer data (m/s^2^), respectively.

### Sample size considerations

Sample size adequacy was evaluated using a precision-based approach for ICC estimation. A post hoc calculation according to Bonett indicated that 79 participants were required, assuming an expected ICC of 0.75 and a 95% confidence interval width of 0.20. Task-specific analyses included 75–82 participants.

### Statistical analysis

IBM SPSS® Statistics 32 and R 4.6.1 were used for statistical analyses.

Agreement was evaluated in the combined cohort using intraclass correlation coefficients (ICCs) calculated for each outcome measure and balance task with a two-way mixed-effects, absolute-agreement, single-measurement model [38]. ICCs were estimated using restricted maximum likelihood, with 95% confidence intervals obtained through Monte Carlo simulation. ICC values of 0.50 to 0.75, 0.75 to 0.90, and >0.90 were interpreted as moderate, good, and excellent reliability, respectively [39].

Bland-Altman analyses were performed using observations from all four balance tasks. Differences (the wearable sensor system minus the smartphone-based system) were plotted against the mean of the two systems, with the wearable sensor system treated as the comparison method. Bias was defined as the mean difference and 95% limits of agreement were calculated as bias ±1.96 standard deviations. Task conditions were distinguished by color in the plots.

To assess proportional bias, regression-based Bland-Altman analyses were performed using linear mixed-effects models. The inter-system difference (the wearable sensor system minus the smartphone-based system) was specified as the dependent variable, the mean of the two methods as the independent variable, and participant was included as a random intercept to account for repeated observations across tasks. Regression slopes with 95% confidence intervals were reported.

Analyses of demographic associations and comparisons between balance tasks were restricted to the healthy cohort to evaluate effects on balance performance without the confounding influence of acute vestibular dysfunction.

Non-parametric task comparisons were performed using Friedman’s test with Dunn-Bonferroni post hoc comparisons.

Demographic associations were analyzed separately for each balance task using Spearman’s rank correlation and Mann-Whitney U tests. P-values were adjusted for multiple comparisons using the Holm method, separately for each demographic variable across all tasks and outcome measures. Participants with AVS and healthy participants were compared in task 1 (eyes open) using smartphone-derived outcomes, as incomplete tests were increasingly common in tasks 2–4. Group differences were assessed using Mann-Whitney U tests, and effect sizes were calculated as *r* = *Z*/√*N*.

## Results

### Demographic data

A total of 54 healthy participants (28 women) and 28 participants with acute vestibular syndrome (17 women) were recruited and included in the study (Table 1).

**Table 1.** Participant characteristics and balance task completion rates in healthy participants and participants with acute vestibular syndrome (AVS). Continuous variables are presented as median (IQR). Categorical variables are presented as n (%). Task completion rates are presented as the proportion of participants maintaining balance for ≥25 s, reported as n/N (%).

| ***Baseline*** | ***Healthy (n=54)*** | ***AVS (n=28)*** | ***Total (n=82)*** |
|---|---|---|---|
| *Age (years)* | 53.0 (39.0–67.0) | 54.0 (39.8–67.2) | 53.5 (39.0–67.0) |
| *Weight (kg)* | 72.8 (65.7–80.4) | 75.7 (64.2–86.0) | 73.8 (65.0–82.5) |
| *Height (cm)* | 169.5 (162.8–176.2) | 171.5 (164.5–181.9) | 170.0 (163.1–176.9) |
| *BMI* | 25.0 (23.1–27.1) | 24.4 (22.8–29.6) | 24.9 (22.9–27.4) |
| *Sex (f/m)* | 28/54 (52%) | 17/28 (61%) | 45/82 (55%) |
| ***Task Completion*** |  |  |  |
| *Eyes open (task 1)* | 54/54 (100%) | 19/28 (68%) | 73/82 (89%) |
| *Eyes closed (task 2)* | 31/54 (57%) | 3/28 (11%) | 34/82 (41%) |
| *Eyes open head turning (task 3)* | 54/54 (100%) | 14/28 (50%) | 68/82 (83%) |
| *Eyes closed head turning (task 4)* | 30/54 (56%) | 2/28 (7%) | 32/82 (39%) |

Associations between demographic characteristics and postural sway outcomes were evaluated in the healthy cohort only. Age was positively correlated with several postural sway outcomes in tasks 1 and 3 (i.e., tasks with open eyes) for both systems (Spearman’s ρ = 0.42–0.59, Holm-adjusted p < 0.05), but not in tasks 2 and 4 (i.e., tasks with closed eyes). A negative correlation was observed between BMI and sway magnitude measured by the wearable sensor system in task 2 (ρ = −0.44, Holm-adjusted p = 0.023). No significant associations were observed for sex, weight, or height after correction for multiple comparisons (data not shown).

### Task completion

Task completion rates differed between cohorts and task conditions (Table 1). Completion rates were highest in healthy participants and lowest in participants with AVS, particularly during tasks performed without visual input. Participants unable to perform a task sufficiently to generate a valid measurement were classified as non-completers.

### Concurrent agreement between smartphone and wearable system

Agreement analyses included 75–82 participants with valid paired measurements. A sensitivity analysis showed near-identical sway magnitude estimates between the original and resampled wearable sensor system data (ICC = 1.00), while sway-path velocity and acceleration showed strong rank-order associations (Spearman ρ = 0.97 and 0.96, respectively).

Agreement between systems was evaluated using intraclass correlation coefficients (ICC) and Bland-Altman analyses. As shown in Table 2, all outcome measures demonstrated good to excellent agreement. ICC values ranged from 0.88 to 0.98 across outcomes and tasks, with relatively narrow confidence intervals.

**Table 2.** Intraclass correlation coefficient (ICC) analysis for absolute agreement was used to compare the smartphone-based system and the wearable sensor system, for sway magnitude and sway-path in each balance task. Sample size varies between tasks because some participants with acute vestibular syndrome (AVS) did not contribute valid paired measurements to all four tasks. CI = confidence interval.

|  | ***Task*** | ***ICC (95% CI)*** | ***Significance*** | ***n*** |
|---|---|---|---|---|
| *Sway magnitude (°)* | *Eyes open (task 1)* | 0.88 (0.82–0.92) | p<0.01 | 82 |
|  | *Eyes closed (task 2)* | 0.94 (0.91–0.96) | p<0.01 | 79 |
|  | *Eyes open head turning (task 3)* | 0.90 (0.84–0.93) | p<0.01 | 77 |
|  | *Eyes closed head turning (task 4)* | 0.93 (0.90–0.96) | p<0.01 | 75 |
| *Sway-path velocity (°/s)* | *Eyes open (task 1)* | 0.97 (0.96–0.98) | p<0.01 | 82 |
|  | *Eyes closed (task 2)* | 0.98 (0.97–0.99) | p<0.01 | 79 |
|  | *Eyes open head turning (task 3)* | 0.94 (0.92–0.96) | p<0.01 | 77 |
|  | *Eyes closed head turning (task 4)* | 0.92 (0.89–0.95) | p<0.01 | 75 |
| *Sway-path acceleration (m/s<sup>2</sup>)* | *Eyes open (task 1)* | 0.96 (0.94–0.97) | p<0.01 | 82 |
|  | *Eyes closed (task 2)* | 0.95 (0.92–0.97) | p<0.01 | 79 |
|  | *Eyes open head turning (task 3)* | 0.96 (0.94–0.97) | p<0.01 | 77 |
|  | *Eyes closed head turning (task 4)* | 0.95 (0.93–0.97) | p<0.01 | 75 |

Bland-Altman analysis (Figure 3) showed minimal bias for sway magnitude (0°; limits of agreement [LoA] -0.47° to 0.47°) and sway-path acceleration (0.52 m/s^2^; LoA -0.57 to 1.61 m/s^2^). Sway-path velocity demonstrated a larger bias (3.8 °/s; LoA -12.8 to 20.4 °/s), with higher values recorded by the wearable sensor system than the smartphone-based system (41.3 vs. 37.5 °/s). Inter-system differences increased with increasing sway-path acceleration and velocity.

**Figure 3.**
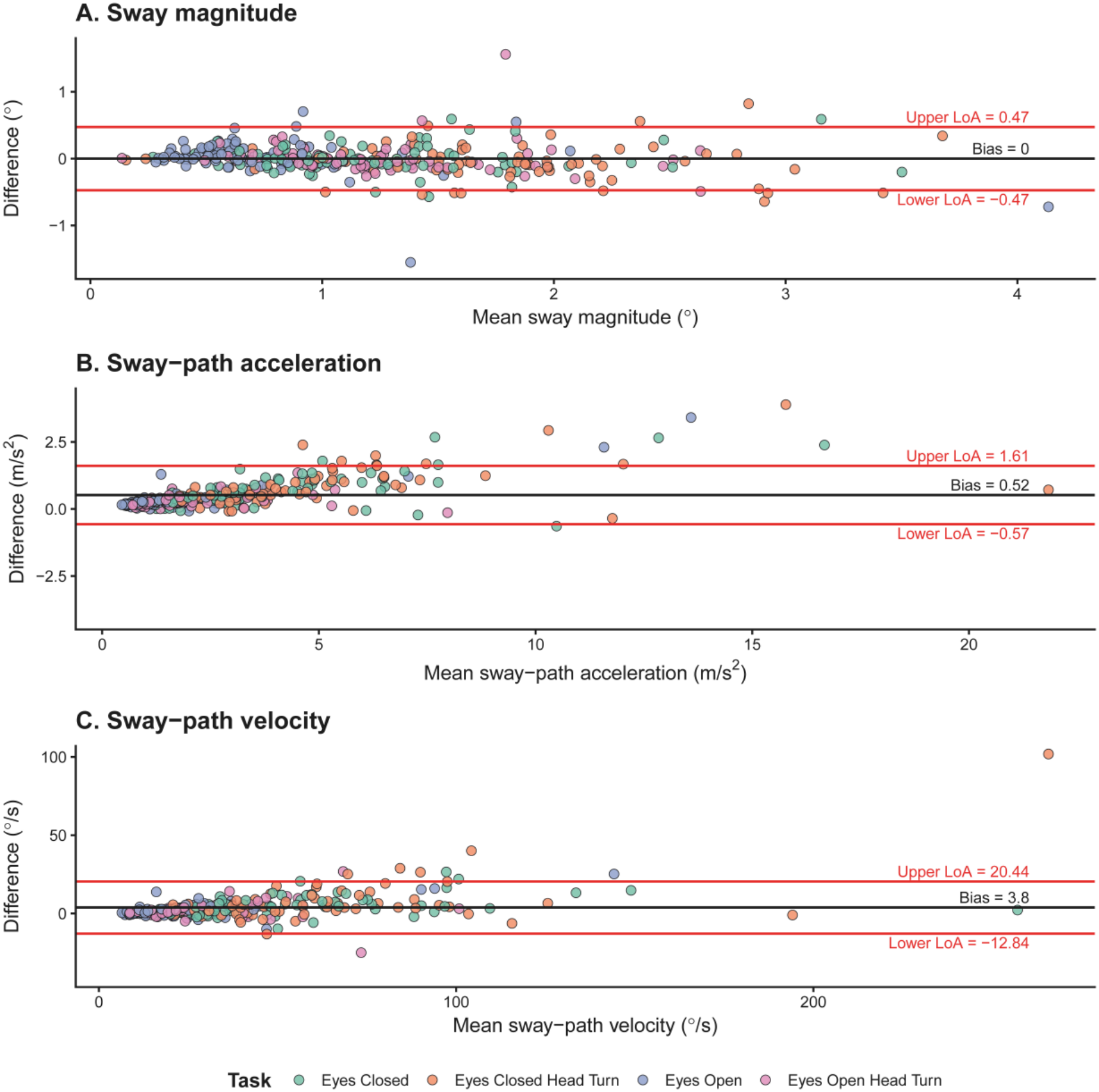
Bland-Altman analyses comparing the smartphone-based system and the wearable sensor system for (A) sway magnitude, (B) sway-path acceleration, and (C) sway-path velocity in 82 participants (54 healthy participants and 28 participants with acute vestibular syndrome (AVS)). Data from all four balance tasks are shown, with colors indicating task condition. Differences were calculated as the wearable sensor system minus the smartphone-based system. The black line denotes the mean bias and the red lines denote the limits of agreement (LoA) (±1.96 SD).

Regression-based Bland-Altman analyses demonstrated proportional bias for all outcome measures. Differences decreased with increasing sway magnitude (slope = -0.060, 95% CI -0.098 to -0.021, p = 0.003) but increased for sway-path velocity (slope = 0.142, 95% CI 0.120 to 0.163, p < 0.001) and sway-path acceleration (slope = 0.148, 95% CI 0.133 to 0.162, p < 0.001).

### Task comparison

Task comparison analyses were performed in the healthy cohort only. Increased task difficulty resulted in higher sway magnitude and sway-path in both systems (Figure 4, Table 3). The eyes-open task (task 1) yielded the lowest values, whereas the eyes-closed head-turning task (task 4) yielded the highest.

Tasks 2 (eyes closed) and 3 (eyes open with head turning) showed similar sway magnitude but differed in sway-path velocity and acceleration, with higher values during the eyes-closed condition (Table 4). Although sway-path velocity and acceleration were numerically higher during task 4 than task 2, only smartphone-derived sway-path acceleration showed a statistically significant difference (p = 0.02).

**Figure 4.**
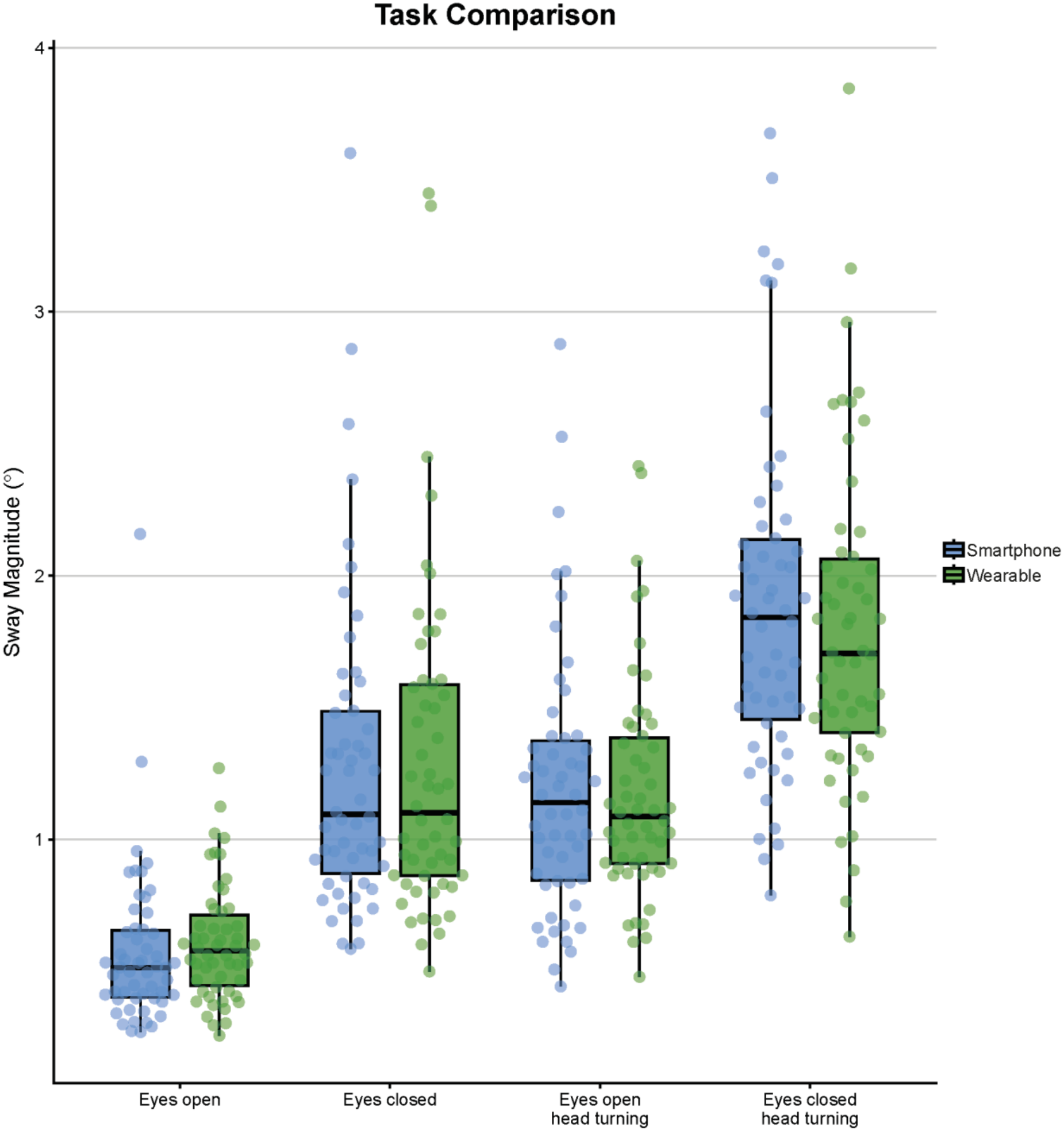
Comparison of sway magnitude across four balance tasks in 54 healthy participants: task 1 (eyes open), task 2 (eyes closed), task 3 (eyes open with head turning), and task 4 (eyes closed with head turning). Outcome measures were based on data from the smartphone-based system (blue boxes) and the wearable sensor system (green boxes). Median values are represented by black lines within each box, with the upper and lower box limits corresponding to the first and third quartiles, respectively. Whiskers extend to the most extreme values within 1.5 times the interquartile range.

**Table 3.** Comparison of balance-task performance measured using the smartphone-based system and the wearable sensor system in 54 healthy participants. Median values are presented for pairwise comparisons between balance tasks. Statistical comparisons were performed using Friedman’s test followed by Dunn-Bonferroni post hoc tests.

|  |  |  |  |  |  |
|---|---|---|---|---|---|
| *Sway magnitude (°)* | Eyes open (task 1) vs.<br>Eyes closed (task 2) | 0.51 vs. 1.10 | p<0.01 | 0.58 vs. 1.10 | p<0.01 |
|  | Eyes open (task 1) vs.<br>Eyes open head turning (task 3) | 0.51 vs. 1.14 | p<0.01 | 0.58 vs. 1.09 | p<0.01 |
|  | Eyes open (task 1) vs.<br>Eyes closed head turning (task 4) | 0.51 vs. 1.84 | p<0.01 | 0.58 vs. 1.71 | p<0.01 |
|  | Eyes closed (task 2) vs.<br>Eyes open head turning (task 3) | 1.10 vs. 1.14 | p=1.00 | 1.10 vs. 1.09 | p=1.00 |
|  | Eyes closed (task 2) vs.<br>Eyes closed head turning (task 4) | 1.10 vs. 1.84 | p<0.01 | 1.10 vs. 1.71 | p<0.01 |
|  | Eyes open head turning (task 3) vs.<br>Eyes closed head turning (task 4) | 1.14 vs. 1.84 | p<0.01 | 1.09 vs. 1.71 | p<0.01 |
| *Sway-path velocity (°/s)* | Eyes open (task 1) vs.<br>Eyes closed (task 2) | 12.2 vs. 34.3 | p<0.01 | 12.9 vs. 38.2 | p<0.01 |
|  | Eyes open (task 1) vs.<br>Eyes open head turning (task 3) | 12.2 vs. 19.7 | p<0.01 | 12.9 vs. 21.4 | p<0.01 |
|  | Eyes open (task 1) vs.<br>Eyes closed head turning (task 4) | 12.2 vs. 48.6 | p<0.01 | 12.9 vs. 52.8 | p<0.01 |
|  | Eyes closed (task 2) vs.<br>Eyes open head turning (task 3) | 34.3 vs. 19.7 | p<0.01 | 38.2 vs. 21.4 | p<0.01 |
|  | Eyes closed (task 2) vs.<br>Eyes closed head turning (task 4) | 34.3 vs. 48.6 | p = 0.27 | 38.2 vs. 52.8 | p = 0.32 |
|  | Eyes open head turning (task 3) vs.<br>Eyes closed head turning (task 4) | 19.7 vs. 48.6 | p<0.01 | 21.4 vs. 52.8 | p<0.01 |
| *Sway-path acceleration (m/s<sup>2</sup>)* | Eyes open (task 1) vs.<br>Eyes closed (task 2) | 0.80 vs. 2.51 | p<0.01 | 1.07 vs. 3.10 | p<0.01 |
|  | Eyes open (task 1) vs.<br>Eyes open head turning (task 3) | 0.80 vs. 1.14 | p<0.01 | 1.07 vs. 1.52 | p<0.01 |
|  | Eyes open (task 1) vs.<br>Eyes closed head turning (task 4) | 0.80 vs. 3.43 | p<0.01 | 1.07 vs. 4.07 | p<0.01 |
|  | Eyes closed (task 2) vs.<br>Eyes open head turning (task 3) | 2.51 vs. 1.14 | p<0.01 | 3.10 vs. 1.52 | p<0.01 |
|  | Eyes closed (task 2) vs.<br>Eyes closed head turning (task 4) | 2.51 vs. 3.43 | p = 0.02 | 3.10 vs. 4.07 | p = 0.07 |
|  | Eyes open head turning (task 3) vs.<br>Eyes closed head turning (task 4) | 1.14 vs. 3.43 | p<0.01 | 1.52 vs. 4.07 | p<0.01 |

### Eyes-open task: AVS versus healthy participants

Using outcome measures derived from the smartphone-based system, participants with AVS demonstrated greater postural sway than healthy participants during the eyes-open task. Median sway magnitude was 0.86° (IQR 0.64-1.13) in the AVS cohort compared with 0.51° (IQR 0.40-0.66) in the healthy cohort. Similarly, sway-path velocity was higher in participants with AVS (31.61 [19.30– 39.89] vs. 12.24 [9.51–18.27] °/s), as was sway-path acceleration (2.16 [1.47–2.65] vs. 0.78 [0.59– 1.08] m/s^2^). All comparisons were statistically significant (Mann-Whitney U tests, all p < 0.001), with moderate-to-large standardized effect sizes (r = 0.48-0.58).

## Discussion

Evaluating and quantifying balance disturbances can be challenging as clinical tests are subjective and imprecise [5]. The use of movement analyses may be a way forward to improve accuracy and reliability. In this study we showed that movement analyses using a smartphone attached to the lumbar region to measure pelvic movement differentiated between balance tasks of varying difficulty. The smartphone-based outcome measurements were comparable to those from a more advanced wearable sensor system. Furthermore, the smartphone-based system could differentiate between the acute vestibular syndrome (AVS) and control groups in the least demanding balance task (eyes open on a foam pad); a test that most of the AVS cohort could perform despite their symptoms. This indicates that movement analysis may detect balance deficits, and thereby differentiate between patients and controls, even when the patients are able to perform the task.

### Demographics

Maintenance of balance requires the integration of vestibular function, proprioception, visual feedback and the cerebellum [4]. Increased age, vestibular dysfunction, neurological disorders, hearing impairment and visual impairment are factors often associated with impaired balance and increased risk for falls [21–23,30,40,41]. In our study we identified weak correlations between sway and age when performing balance tasks with eyes open. Some studies have argued that with increased age our ability to handle conflicting sensory input is diminished, which could explain why we identified a correlation for tasks with eyes open, but not with eyes closed [42].

### Agreement between methods

This study demonstrated good agreement between the smartphone-based system and the pelvic sensor from the wearable sensor system. Mean differences were small and limits of agreement were relatively narrow for sway magnitude and sway-path acceleration, whereas sway-path velocity showed larger differences between systems. Although ICCs indicated good to excellent agreement across all tasks, Bland-Altman analyses revealed increasing disagreement with increasing movement intensity and range, indicating that the methods are not fully interchangeable at higher values. This may reflect differences in sensor sensitivity, potentially related to smartphone signal processing, or slight differences in sensor placement.

Overall, the findings suggest that the smartphone-based system captures similar balance constructs as the wearable sensor system. A strength of the study was the inclusion of participants with AVS, allowing agreement to be evaluated in a clinically relevant patient population.

### Task and group comparisons

All outcome measures differentiated between balance tasks using both systems, indicating sensitivity to varying levels of balance challenge despite the observed proportional bias. Tasks 2 (eyes closed) and 3 (eyes open, head turning) yielded similar estimations of sway magnitude but differed regarding sway-path, suggesting that the eyes closed-condition provoked similar quantities of sway but with higher acceleration. Together, these findings suggest that the balance tasks challenged different sensory components of postural control and that the selected outcome measures were sensitive to these differences.

Group comparisons were done for task 1, showing increased levels of sway in the AVS cohort compared to healthy controls, which is consistent with previous findings in patients with an acute vestibular deficits [17].

### Applicability

The smartphone-based system is easy to implement and may be suitable for routine clinical use. The balance tasks resemble common clinical assessments while providing additional challenges through the use of a foam pad.

Sway magnitude, sway-path acceleration, and sway-path velocity may have utility for monitoring balance rehabilitation and assessing balance performance. In the present study, all three measures were higher in participants with AVS than in healthy participants during the simplest balance condition (eyes open). These findings suggest that an open-eyes task is sensitive enough to assess relevant balance impairments. The more difficult tasks could be used to follow up vestibular recovery at later stages. From a practical perspective, the smartphone-based system may be preferable when simplicity, accessibility, and minimal setup requirements are prioritized, whereas the wearable sensor system may be advantageous when more detailed motion analysis is required. Further studies are needed to establish the clinical utility of these outcome measures.

### Limitations

The wearable sensor data was downsampled from 100 Hz to 40 Hz to match the smartphone sampling rate. Sensitivity analyses indicated that sway magnitude was largely unaffected, whereas sway-path velocity and acceleration were more dependent on sampling frequency. Initiation and stop events were visually identified by a single assessor; inter-rater reliability was not evaluated and some uncertainty in trial segmentation cannot be excluded.

Agreement analyses included both healthy participants and participants with AVS, whereas demographic and task-comparison analyses were restricted to the healthy cohort. Bland-Altman analyses were not formally adjusted for repeated observations. Finally, slight sensor misalignment and the use of a single smartphone model may have influenced agreement estimates and limit generalizability to other devices.

## Conclusion

A smartphone-based movement analysis system demonstrated good to excellent agreement with a wearable pelvic sensor for balance assessment in healthy individuals and participants with acute vertigo. However, magnitude-dependent bias, particularly for sway-path measures, increased inter-system disagreement at higher movement intensities. The smartphone-based system appears to be a practical alternative when accessible balance assessment is needed, although the methods are not fully interchangeable across the measurement range.

Despite this limitation, the smartphone-based system was able to detect balance impairments in participants with acute vertigo, supporting its potential clinical utility. Further validation in a larger AVS cohort is warranted.

## Acknowledgements

The authors thank Mariann Haapalahti and all study participants for their valuable contributions to this research.

## Data Availability Statement

The datasets underlying the findings of this study will be made publicly available upon publication as Supporting Information files accompanying the journal article. Researchers may contact the corresponding author for access to the materials during peer review.

## CRediT authorship contribution statement

Conceptualization, E.F., S.S., H.G., F.Ö. and J.S.; Methodology, H.G., F.Ö., S.S., J.S. and E.F.; Software, E.F., F.Ö., H.G.; Validation, E.F., F.Ö., S.S., J.S. and H.G.; Formal Analysis, E.F., H.G. and F.Ö.; Investigation, E.F.; Resources, E.F., H.G., F.Ö., and J.S.; Data curation, E.F., H.G. and F.Ö.; Writing - Original Draft Preparation, E.F.; Writing - Review & Editing, E.F., S.S., H.G., J.S. and F.Ö.; Visualization, E.F., H.G. and J.S.; Supervision, H.G., F.Ö. and J.S.; Project Administration, E.F., H.G., F.Ö., and J.S.; Funding Acquisition, J.S.

